# Medication adherence at a telemedicine and medication delivery service in Haiti: A pragmatic cross-sectional observational study

**DOI:** 10.64898/2026.12.07.26369842

**Authors:** Molly B. Klarman, Youseline Cajusma, Jude Ronald Beausejour, Lerby Exantus, Valery M. Beau De Rochars, Chantale Baril, Ben J. Brintz, Eric J. Nelson

**Author notes:** Corresponding author Molly Klarman, 2055 Mowry Rd Gainesville FL.

## Abstract

A telemedicine and medication delivery service (TMDS) is one approach to improve healthcare access by reducing logistical barriers. However, communication breakdowns can occur at multiple points throughout the workflow, creating vulnerabilities that may compromise medication adherence. We conducted a pragmatic cross sectional observational study to characterize medication adherence and identify opportunities for quality improvement at a pediatric TMDS in Haiti. This study was conducted within a larger implementation-science study on the TMDS model. Herein, a quantitative evaluation framework was used to analyze three main components of treatment plan adherence: initiation, implementation, and persistence. Caregivers were interviewed by research staff 12-48 hours after TMDS engagement. Univariable and multivariable statistical analyses were conducted to identify factors associated with non-adherence. Analyses focused on the most common interventions: oral antibiotic for bacterial infections, paracetamol for fever, and oral rehydration solution (ORS) for dehydration. A total of 258 caregiver-patient pairs were enrolled from December 23, 2021, to September 21, 2022. Medication initiation and correct implementation rates were, respectively, 94% (130) and 76% (103) for oral antibiotics, 91% (127) and 75% (100) for paracetamol, and 73% (150) and 74% (151) for ORS. Non-initiation events were most often explained by an improvement in the medical condition (55%; 61). For both univariable and multivariable analyses, few factors were consistently associated with non-adherence across treatment plans. Among univariable analyses, decreased adherence was associated with lower-level caregiver education, in-person provider handoff, and paracetamol initiation for first-time callers. Among multivariable analyses, the odds of initiating ORS and correctly implementing antibiotics were lower among older patients. The findings suggest that while most caregivers initiated treatment, meaningful and actionable gaps in implementation were identified. Targeted strategies to improve communication and support users at risk of non-adherence are needed. These improvements will assure the TMDS model achieves its mission of providing high-quality healthcare for those who face barriers accessing in-person care.

**DEFINITIONS:** *Adherent.* For the purposes of this study the following proxies were used to assess adherence: A caregiver was classified as being adherent for the measure of initiation if they reported administering the medication or fluids at least once prior to the study visit. A caregiver was classified as being adherent for the measure of implementation if the caregiver could correctly recall or demonstrate all the implementation steps correctly. A caregiver was classified as being adherent for the measure of persistence if the caregiver could correctly recall the regimen duration.

*Information transfer*. This phrase represents a subset of the treatment plan handoff process. For all patients, information transfer includes providing caregivers with a medication form that specifies the medication name, concentration, dose, route, frequency, duration, and quantity dispensed. For caregivers receiving medication delivery alone without an in-person encounter with a healthcare provider, information transfer also included viewing instructional videos on a tablet provided by the delivery staff member.

*Medications and associated materials.* Associated materials consist of non-medical items necessary to enact a treatment plan, such as purified water for reconstituting powder for oral suspensions or measuring cups marked with the child’s dose.

*Repeat user.* A caregiver who has contacted the TMDS previously for any child in their household.

*TMDS interaction*. The characteristics related to how the caregiver-patient pair interacts with the TMDS. It can refer to the type of care the patient receives (in-person exam with delivery or delivery alone), the type of treatment plan the patient receives, or the caregiver’s history with the TMDS (first-time user or repeat user).

## INTRODUCTION

A telemedicine and medication delivery service (TMDS) can improve healthcare access by reducing logistical barriers. This model integrates virtual triage and assessment at a call center with medication delivery to households, enabling timely access to care without requiring patients to leave home^1^. One limitation of this model is the risk of communication breakdowns during both the virtual and in-person components of the encounter^2^. The breakdowns may occur because of limited ability to assess patients’ health literacy, absence of nonverbal cues, and technology failures^2^. These challenges can result in several negative implications for care, including medication non-adherence^3^. To better understand adherence within this context, our objective was to quantify medication non-adherence and characterize contributing factors to non-adherence at a TMDS in Haiti. We sought to identify opportunities for quality improvement to inform safe and effective deployment and the scale-up of similar models.

Medication non-adherence is not unique to this specific TMDS use-case. It is a global problem spanning diverse healthcare delivery models, health conditions, and settings. It may be particularly challenging in low- and middle-income countries (LMICs), where adherence can be influenced by factors including healthcare access, medication availability, health literacy, beliefs about traditional medicine, and health workforce shortages^4–6^. Characterizing the extent of medication non-adherence and contributing factors is important given its consequences on health outcomes and health systems costs^7^. Therefore, we use a conceptual approach to quantitively address our research objective.

Approaches to studying medication non-adherence are generally informed by different theoretical and conceptual frameworks that provide structure for assessing adherence, characterizing determinants of non-adherence, and identifying opportunities for improvement. Adherence is a continuum of processes, and the ABC taxonomy provides standardized definitions that divide adherence into measurable components (initiation, implementation, discontinuation, and persistence)^8^. To characterize factors contributing to non-adherence we used the five interacting dimensions proposed by The World Health Organization (WHO): social and economic factors, healthcare system and provider factors, medical condition related factors, therapy related factors, and patient related factors.^9^ To identify opportunities for quality improvement, we drew on the Medication Adherence Context and Outcomes (MACO) framework, which considers the contexts (settings), in which medication management occurs and the processes involved across the treatment journey^10^. Both frameworks can be adapted to different healthcare settings and are relevant to LMIC and TMDS contexts. The WHO framework allows for adherence to be studied within the broader social, healthcare, and treatment environment rather than a characteristic of the patient alone. The MACO framework allows solutions to be developed across the multiple steps of the TMDS workflow.

Our team has been developing a pediatric TMDS called MotoMeds through the Improving Access to Care and Treatment (INACT) research study series. The rationale for this approach is that early access to basic clinical recommendations and low-cost medications for uncomplicated, pre-emergent illnesses can avert progression to high-cost emergencies. We initially identified an unmet need for access to care when clinics are closed and/or when patients are isolated by geography and poverty^11^. Over a ten-year period, subsequent studies evaluated the feasibility, clinical safety, scalability and portability of the TMDS^1, 12–15^. As we work towards broader deployment of pediatric TMDSs and similar models at regional and national levels, understanding the extent to which families adhere to treatment plans is an outstanding priority.

## METHODS

### Ethics statement

This study was approved by both the University of Florida Institutional Review Board (202002693) and the Comité National de Bioéthique (National Bioethics Committee of Haiti; Ref2021-11). The study was nested within a larger primary study evaluating a scalable TMDS workflow, which was conducted from January 20, 2021, to September 21, 2022^13^.

### Study design

We performed a cross-sectional observational evaluation of treatment plan handoffs from TMDS providers to caregivers. A medication adherence framework encompassing three components, initiation, implementation, and persistence, was applied^8^.

### Study population

The study took place in Gressier (population approximately 36,400), which is characterized by rural and semi urban areas and Les Cayes (population approximately 152,000), which is predominantly urban^16^. These values are estimates because no recent census has been conducted since 2003 and significant regional immigration has occurred due to violence in the capital, Port-au-Prince^17^.

### Recruitment and enrollment criteria

Adult/child participant pairs were recruited among TMDS users who were enrolled in the parent study. The adherence study was introduced to potential participants at the conclusion of the virtual exam during their initial contact with the TMDS, in a manner that did not delay or disrupt care. Eligibility criteria for the nested adherence study included criteria from the primary study: adult caregivers who contacted the TMDS regarding a sick child aged ≤10 years. Additional eligibility criteria for the adherence component were that the treatment plan include either medication delivery alone or an in-person exam with medication delivery, and that the caregiver be available for a household visit 12-48 hours after the treatment plan handoff. Cases were excluded if the treatment plan included ORS as a precautionary measure for symptoms other than diarrhea or vomiting (e.g., fever). Enrollment was limited to the first three eligible participants each night, and no enrollment occurred on Fridays. Written informed consent was obtained by research staff at the start of the adherence study visit.

### Study workflow

This study was conducted within the following TMDS workflow (Figure 1); A parent or caregiver of a sick child called the TMDS between 6PM-5AM, after which a nurse conducted a virtual exam by asking the parent about the child’s symptoms and medical history. Providers referenced TMDS specific clinical guidelines derived from WHO materials to assess illness severity, make a preliminary diagnosis, determine treatment location, recommend medications and fluids, and provide follow-up advice. On-call doctors were available to advise on cases that fell outside the guidelines or involved unique situations. Cases assessed as severe were referred directly to hospital care. Among cases residing within a delivery zone, those with higher clinical uncertainty received an in-person exam and medication delivery, whereas cases with lower clinical uncertainty received medication delivery alone. The primary study compared clinical and operational outcomes between this scalable workflow and a prior non-scalable workflow in which all cases received paired virtual and in-person exams.

**Figure 1.**
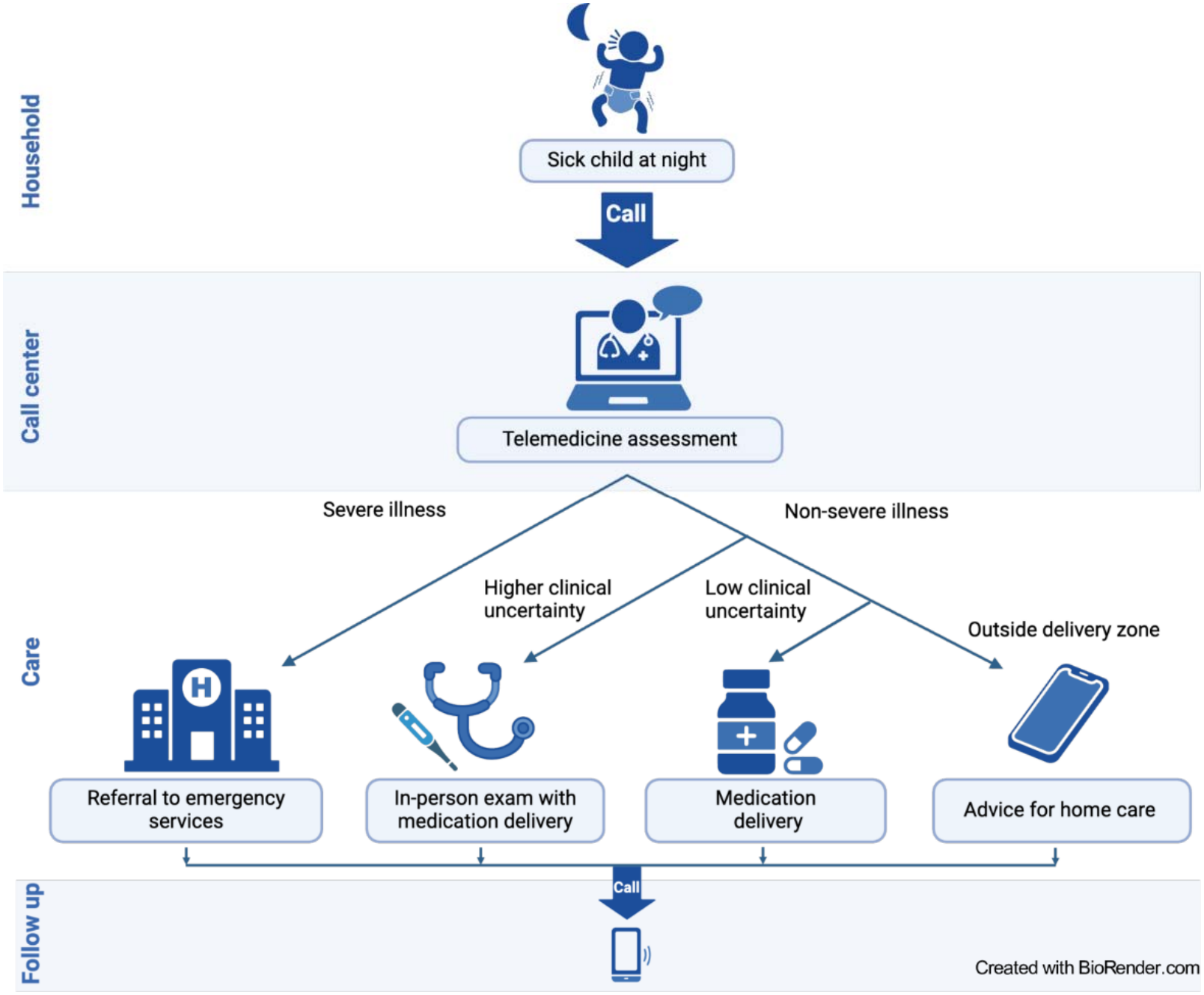
Workflow of a telemedicine and medication delivery service (TMDS). A caretaker of a sick child contacts the call center, where a provider uses TMDS specific clinical decision support tools (electronic or paper) to triage and assess the child. Patients assessed as having severe illness are referred directly to emergency care. Patients with non-severe illness who reside within a delivery zone receive an in-person exam at their home with medication delivery when clinical uncertainty is higher and a medication delivery alone when clinical uncertainty is low. Patients residing outside the delivery zone receive advice for home management. All patients receive a follow up at 24 hours and or 10 days to assess clinical status and obtain feedback on the service.

In this context, medication adherence was evaluated following ‘treatment plan handoffs’, defined as the process by which TMDS personnel (clinical providers and delivery drivers) communicated treatment instructions and delivered medications and associated materials to families following a child’s virtual or in-person exam. Treatment plan handoffs were conducted virtually for cases receiving medication delivery alone and in-person for cases receiving an in-person exam with medication delivery. Virtual handoffs consisted of two components. First, at the conclusion of the virtual exam, a nurse provider explained preparation and administration steps over the phone, referencing a standardize checklist of key information to convey. Second, at the time of medication delivery, drivers transferred medications to caregivers at their home and used a tablet to share instructional videos of a nurse provider demonstrating medication preparation and administration procedures. In-person handoffs occurred following in-person exams at the household, during which providers directly explained relevant procedures to caregivers and dispensed the recommended medications.

This study focused on high priority conditions commonly managed by the TMDS: oral antibiotics for suspected systemic bacterial infection, oral rehydration solution (ORS) for dehydration and oral paracetamol primarily for fever, zinc as supportive care for diarrheal disease, benzyl benzoate for cutaneous acariasis (scabies), topical dermatologic creams (antibacterial, antifungal, antiinflammation), ondansetron for emesis or nausea, oral nystatin for oral fungal infection, inhaled salbutamol for reactive airway disease (asthma), and bulb suction for nasal congestion^1, 12^. Instructional videos were available for all treatment plans except topical creams, salbutamol, and bulb suction. An additional video explained how to interpret the medication form that was provided during all handoffs. The medication form included medication name, concentration, dose, route, frequency, duration, and quantity dispensed and was intended to facilitate correct treatment implementation.

### Data collection

Data were collected from December 23, 2021, until the conclusion of the parent study on September 21, 2022. Two clinical researchers (CR), who also worked as TMDS providers, conducted adherence study visits, one based in Gressier and the other in Les Cayes. After obtaining informed consent the CR administered a structured survey using mobile REDCap on a tablet. The survey included sections on sociodemographic information, type of TMDS interaction, and adherence outcomes (initiation, implementation, and persistence) tailored to each treatment plan type.

Depending on the timing of the visit relevant to treatment plan handoff and whether medication initiation had occurred some questions were asked prospectively and others retrospectively. Additionally, caregivers were given materials and asked to demonstrate how they prepared or would prepare ORS, reconstitute a liquid oral antibiotic, and dose liquid antibiotics and paracetamol if the child’s medication handoff included one of these plans. Survey questions corresponded to key implementation and persistence instructions relayed from TMDS providers by phone and through instructional videos.

### Outcome measures

The primary outcome was adherence, defined by initiation, implementation, and persistence, to the treatment plan for oral antibiotics. Secondary outcomes were adherence to treatment plans including ORS, paracetamol, and topical antibiotics or antiparasitic medications. Additional secondary outcomes included adherence to treatment plans involving zinc, benzyl benzoate, nystatin, and ondansetron. We also explored caregiver, child, and TMDS interaction characteristics that were associated with initiation and implementation of oral antibiotics, liquid paracetamol, and ORS, treatment plans.

### Analytic approach

Only treatment plans represented in at least 10 cases were included in the analysis. Initiation was defined as ‘adherent’ if the caregiver reported administering the medication or fluids at least once prior to the study visit. Liquid and tablet formulations of paracetamol were combined for the initiation outcome.

Implementation was defined as ‘adherent’ if the caregiver correctly demonstrated or recalled all implementation steps for the given treatment plan. The number of steps ranged from one to five depending on the plan. Persistence was defined as ‘adherent’ if the caregiver correctly identified the recommended duration of treatment. This outcome was not applicable for treatment plans with an ‘as needed’ indication or those requiring a single administration. Participants with missing data were excluded only from analyses of the corresponding variable. Therefore, denominators varied across survey questions within treatment plans according to data availability.

### Statistical approach

For descriptive analyses, adult and child participant characteristics, TMDS interaction details, and adherence outcomes were summarized using medians with interquartile ranges (IQRs) for continuous variables and frequencies with percentages for categorical variables. Adherence outcomes were stratified by treatment plan type and adherence domain, including initiation, implementation, persistence, and caregiver experience and communication. Associational univariable comparisons by each adherence outcome were performed using Fisher’s exact tests for categorical variables and Wilcoxon rank-sum tests for continuous variables. Multivariable logistic regression models were then fit separately for adult and child/case predictors for each adherence outcome. Adult models adjusted for adult caregiver characteristics, while child/case models adjusted for child age group, child sex, repeat TMDS use, service type, and treatment-plan indicators. Predictors with no variation within an outcome-specific analytic sample were dropped from the corresponding model. Results are reported as adjusted odds ratios with 95% confidence intervals (95% CI) and p-values. A two-sided p-value <0.05 was considered statistically significant.

## RESULTS

### Participant characteristics

A total of 258 adult-child pairs were enrolled (Table 1). The number of caregivers eligible to participate and not enrolled because the study visit could not be logistically completed is not available. Among adult participants, the median age was 29 (IQR: 24-35) years, 94% (243) were female, 87% (223) were the parent of the child participant, and 37% (94) had not completed primary school. Among child participants, the median age was 24 (IQR:12-48) months and 48% (123) were female (Table 2). Regarding TMDS interactions, 77% (198) received a medication delivery alone, while the remaining 23% (60) received an in-person exam with medication delivery. Additionally, 29% (75) of children had previously used the TMDS service. The most common treatment plans included ORS (81%; 208), paracetamol (60%; 154), and oral antibiotics (57%; 147).

**Table 1.**
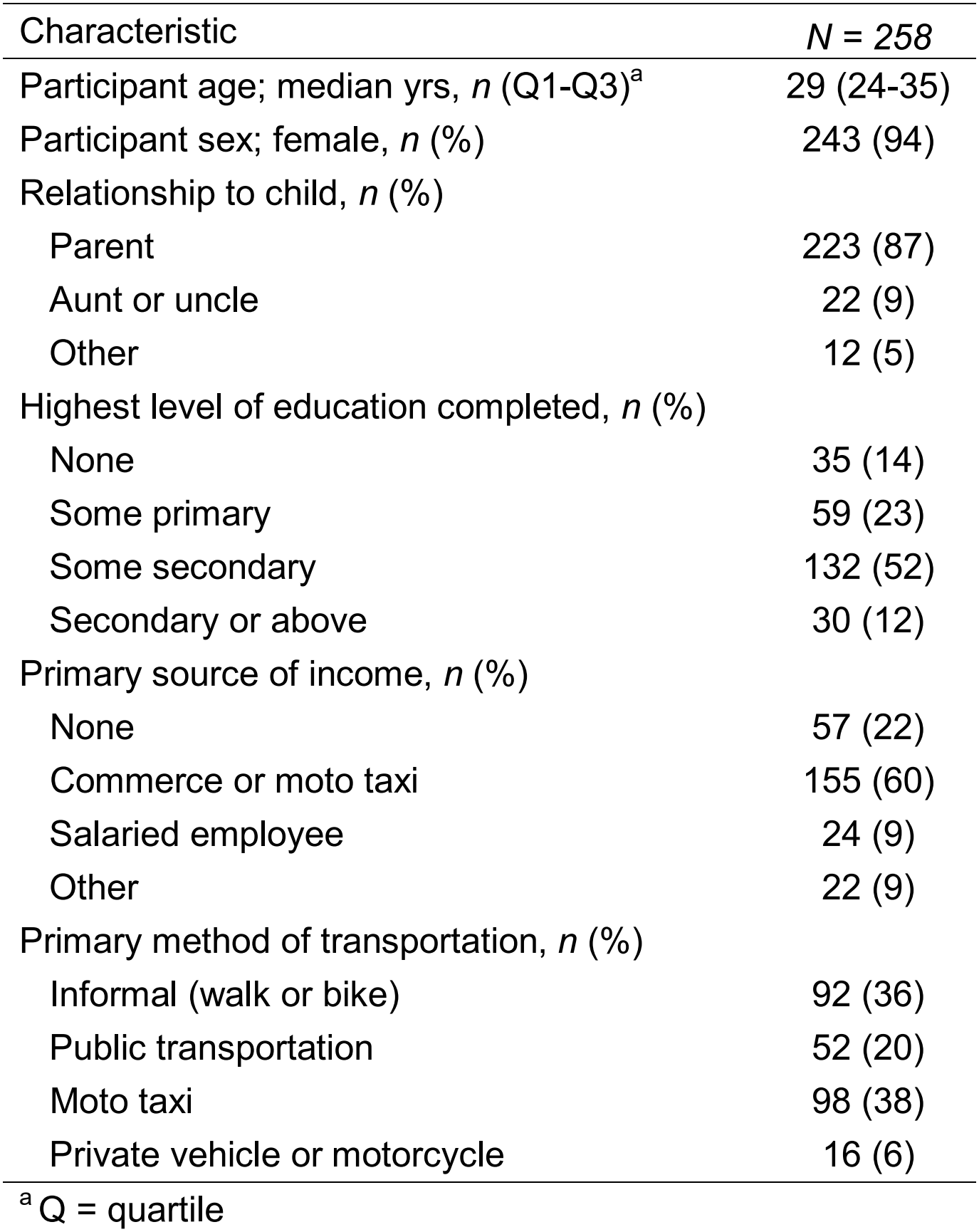
Adult participant characteristics.

**Table 2.** Child participant and case characteristics.

| Characteristic | *N* = 258 |
|---|---|
| Participant age: median months, *n* (Q1-Q3)<sup>a</sup> | 24 (12-48) |
| < 2 months, *n* (%) | 0 |
| 2 months to < 2 yrs, *n* (%) | 124 (48) |
| 2 yrs to < 5 yrs, *n* (%) | 81 (32) |
| 5 yrs to 10 yrs, *n* (%) | 52 (20) |
| Participant sex: female, *n* (%) | 123 (48) |
| Type of service, *n* (%) |  |
| Medication delivery alone | 198 (77) |
| In-person exam with medication delivery<sup>b</sup> | 60 (23) |
| Repeat TMDS user: yes, *n* (%) | 75 (29) |
| Type of treatment plan, *n* (%) |  |
| Dehydration (ORS) | 208 (81) |
| Fever (Paracetamol) | 154 (60) |
| Systemic bacterial infection (Oral antibiotics) | 147 (57) |
| Topical antifungal, antibiotic, or antiparasitic | 67 (26) |
| Other<sup>c</sup> | 79 (31) |

<sup>a</sup> Q = quartile
<sup>b</sup> Instructional videos were not part of the workflow for the 60 cases that included an in-person exam.
<sup>c</sup> Zinc, Odansetron, Nystatin

### Descriptive analysis

#### Medication initiation

83% (529/636) of treatment plans were initiated (Table 3). Ranked initiation rates from high to low were ondansetron at 100% (10/10), oral antibiotics at 94% (130/139), paracetamol at 91% (127/140), zinc at 82% (41/50), ORS at 73% (150/206), and benzyl benzoate at 63% (26/42). The most commonly reported reasons for not initiating a plan (non-initiation) were related to the child’s ‘medical condition’ (55%; 61/111) or ‘patient or caregiver’ circumstances (26%; 29/111) (Table 4). An example of the former was resolution of the child’s vomiting, whereas an example of the latter was that the caregiver was not home to administer the medication. For the information transfer process, 12% (30) of caregivers were unable to produce the paper medication form during the study visit; additionally, 7% (12) of caregivers who received medication delivery alone reported they did not view the required instructional videos.

**Table 3.** Initiation, implementation and persistence rates for different treatment plans.

| Treatment plan | Initiation<br>*n*/Total (%)<sup>a</sup> | Implementation<br>*n*/Total (%) | Persistence<br>*n*/Total (%) |
|---|---|---|---|
| High priority |  |  |  |
| Systemic bacterial infection (Oral antibiotics) | 130/139 (94) | 103/136 (76) | 107/139 (77) |
| Fever (Paracetamol liquid) | 127/140 (91) | 100/134 (75) | --- |
| Dehydration (ORS) | 150/206 (73) | 151/204 (74) | 113/203 (56) |
| Other |  |  |  |
| Fever (Paracetamol tablets) | 13/13 (100) | 6/13 (46) | -- |
| Emesis or nausea (Ondansetron) | 10/10 (100) | 10 (100) | -- |
| Oral fungal infection (Nystatin) | 10/11 (91) | 10/11 (91) | 6/11 (55) |
| Topical creams for other skin problems<sup>b</sup> | 22/25 (88) | -- | -- |
| Supportive care for diarrhea (Zinc) | 41/50 (82) | 43/49 (88) | 30/51 (59) |
| Topical solution for scabies (Benzyl benzoate) | 26/42 (63) | 23/41 (56) | 30/41 (73) |

<sup>a</sup> Ranked by initiation rates
<sup>b</sup> Miconazole, Hydrocortisone, Neomycin

**Table 4.** Enumeration of factors attributed to non-initiation and failed information transfer.

|  |  | Contributing Factors<sup>a</sup> |  |  |  |  |  |
|  | *n*/ Total (%)<br>103/635 | Patient or parent | Medication | Medical condition | Healthcare system or provider | Socio-economic | Other |
|---|---|---|---|---|---|---|---|
| Medical treatment plan | Non-initiation events |  |  |  |  |  |  |
| Topical solution for scabies (Benzyl benzoate) | 16/42 (38) | 6 | 0 | 10 | 0 | 0 | 0 |
| Dehydration (ORS) | 56/206 (27) | 14 | 0 | 34 | 2 | 1 | 4 |
| Supportive care for diarrhea (Zinc) | 9/50 (18) | 2 | 0 | 7 | 1 | 0 | 0 |
| Topical creams for other skin problems<sup>b</sup> | 3/25 (12) | 0 | 1 | 0 | 2 | 0 | 0 |
| Oral fungal infection (Nystatin) | 1/11 (9) | 0 | 0 | 0 | 0 | 0 | 1 |
| Fever (Paracetamol liquid and tablets) | 13/ 53 (8) | 1 | 0 | 9 | 1 | 0 | 2 |
| Systemic bacterial infection (Oral antibiotics) | 9/139 (6) | 6 | 1 | 1 | 2 | 2 | 1 |
| Emesis or nausea (Ondansetron) | 0/10 (0) | 0 | 0 | 0 | 0 | 0 | 0 |
| Total | 107/636 (17) | 29 | 2 | 61 | 8 | 3 | 8 |
| Information transfer from TMDS<sup>c</sup> to caregiver | Failed transfer events |  |  |  |  |  |  |
| Paper medication form | 30/258 (12) | 10 | - | - | 14 | - | 6 |
| Instructional videos<sup>d</sup> | 12/182 (7) | 1 | - | - | 4 | 1 | 7 |
| Total | 42/440 (10) | 11 | 0 | 0 | 18 | 1 | 13 |

<sup>a</sup> Multiple contributing factors could be provided for each treatment plan or information transfer
<sup>b</sup> Miconazole, Hydrocortisone, Neomycin
<sup>c</sup> TMDS = Telemedicine and medication delivery service
<sup>d</sup> Only caregivers of patients who received delivery alone were shown instructional videos: 16 missing

The most common reasons for incomplete information transfer were ‘healthcare system or provider related’ failures to provide caregivers the paper medication form or the instructional videos.

#### Medication implementation

Most caregivers correctly demonstrated or recalled all implementation steps for the use of oral liquid antibiotics (76%;103), ORS (74%;151), and paracetamol (75%;100). Correct implementation rates for other treatment plans varied, ranging from 100% (10) for ondansetron and 91% (10) for nystatin, to 88% (43) for zinc and 56% (23) for benzyl benzoate. Common implementation challenges included recall of the dosing regimens for oral antibiotics and paracetamol, identification of the appropriate water volume for ORS preparation, and completion of the final rinse step during benzyl benzoate application (Additional File 1A).

#### Medication persistence

Among treatment plans with a defined treatment duration, 77% (107) of caregivers correctly recalled the treatment duration for oral antibiotic, compared with 59% (30) for zinc. For ORS, 56% (113) of caregivers correctly reported that prepared ORS can be stored for up to 8 hours. Additionally, 73% (30) correctly identified the need to repeat benzyl benzoate application after 7 days, while 55% (6) correctly reported nystatin should be discontinued upon resolution of symptoms. Caregivers’ prior experience with treatment plans varied, ranging from 81% (114) for previous paracetamol use to 10% (1) for ondansetron. Across treatment plans, more than 90% of caregivers reported understanding the instructions provided by TMDS staff.

### Association analyses

Analyses evaluated factors for an association with non-adherence among the domains of initiation and implementation; the dataset size was insufficient to assess persistence. Analyses focused on factors that could potentially be used to screen callers as well as case or treatment plan types that might benefit from additional guidance. For both univariable and multivariable analyses, few factors were consistently associated with non-adherence across treatment plans. Rather, associations were largely specific to individual treatment plan types and adherence metric.

Among the univariable analyses, caregiver education (17 none; 31 below primary; 69 below secondary; 18 finished secondary) was significantly associated with correct implementation of oral antibiotics (*P*=0.041), with lower rates of correct implementation among less educated caregivers (e.g., 47% for none; 83% finished secondary). Type of TMDS service was significantly associated with correct antibiotic implementation, with lower rates among patients who received an in-person exam with delivery (63%, 24) compared with patients who received a delivery alone (81%; 79). Additionally, first-time callers had lower rates of paracetamol initiation (87%, 90) than repeat callers (100%, 37). Among the multivariable analyses, the odds of initiating ORS were 69% lower among children 2 to <5 years compared to children under 2 years (aOR 0.31; 95%CI 0.14-0.65; p=0.002). Similarly, the odds of correctly implementing antibiotics were 85% lower among children aged 5 to 10 years compared with those less than 2 years (aOR 0.15; 95%CI 0.04-0.59; p=0.007). Additional findings are presented in the supplementary materials (Additional File 1B). Data highlighted in the main text were selected based on sample size, statistical significance, and actionability to improve the TMDS.

## DISCUSSION

This study evaluated treatment plan handoffs between TMDS staff and caregivers using the established medication adherence domains of initiation, implementation, and persistence. We examined factors associated with non-adherence to identify opportunities to improve care at TMDS services. We found that the majority of caregivers initiated their child’s treatment plans. Descriptive analyses revealed that correct implementation varied across treatment plans, with certain steps posing greater challenges to caregivers. Although persistence was not applicable to all treatment plans, distinct challenges with treatment persistence were observed. Inferential analyses revealed that specific caregiver and child characteristics were associated with a higher risk of non-adherence.

The descriptive analyses are organized by the components of initiation and implementation; persistence was unable to be assessed as mentioned above. For the initiation domain, low initiation rates were not unexpected for several treatment plans given the nature of the instructions and associated condition. For example, ORS instructions emphasized replacing ongoing fluid losses from diarrhea or vomiting with an equivalent volume of ORS. Accordingly, some caregivers reported not initiating ORS because the child’s diarrhea or vomiting had resolved. Similarly, scabies cases (parasitic non-bacterial infections) were often accompanied by secondary bacterial skin infections. In these situations, caregivers were instructed to first treat open wounds caused by the infection before applying benzyl benzoate solution to avoid painful adverse effects. Consequently, some caregivers had not initiated scabies treatment within 48-hours, the timeframe this study used to define initiation. These examples highlight a nuance in interpreting non-initiation: in some cases, it may reflect appropriate withholding of treatment, whereas in others it may represent delayed initiation.

In contrast, some non-initiation events appeared less appropriate. For example, some caregivers reported not initiating treatment because they were away from home or apart from their child during the implementation window. Prior studies have shown that caregivers engage in a risk benefit assessment based on their perceptions of the disease and medication^18^. This may suggest that lower perceived urgency contributed to non-initiation. A second example is that caregivers reported not initiating treatment because they had not received the necessary materials (e.g., purified water to prepare ORS). Unlike caregiver perceptions, which may be difficult to modify, system and workflow-related problems are actionable and represent opportunities for institutional quality-improvement initiatives^19, 20^.

For the implementation domain, caregiver interactions with the TMDS and the specific treatment plans were generally novel experiences. Despite the novelty, nearly all caregivers reported understanding the instructions provided. However, their ability to correctly implement the recommended treatment was variable. One example was that caregivers demonstrated the ability to correctly measure a dose of oral medications yet were often unable to correctly recall the daily dosing regimen. Among incorrect antibiotic regimens, caregivers reported that medications should be administered more frequently per day than instructed, posing a risk of toxicity and inadequate doses to complete the full treatment duration. Similarly, a study on medication errors among children discharged from a pediatric hospital in Ghana found that 22% of errors were related to dosing frequency^21^. A second related example is that caregivers did not know the correct amount of water to add to ORS powder. This struggle to correctly prepare ORS has been well documented across diverse settings despite the use of different approaches to provide clear visual and auditory instructions^22–24^. While this represents a relatively benign error for patients taking small volumes of ORS, larger volumes of incorrectly constituted ORS can manifest in electrolyte derangements^25^. A third example occurred with scabies cases in which caretakers struggled to recall that benzyl benzoate solution should be rinsed off the skin the following day; while rare, especially in older children, toxicity may occur if the medication is not rinsed from the skin. These examples highlight a disconnect between caregivers’ perception that they understood the instructions and their ability to recall and accurately implement certain steps. One set of opportunities to address these problems includes proven communication methods such as closed-loop communication (e.g. ‘teach back’) between TMDS staff and caregivers or refining mixed modal messaging (e.g., visual, auditory)^26, 27^ (Figure 2). A second set of opportunities is to simplify treatment by incorporating evidence-based dosing regimens developed to reduce doses per day and duration of treatment^28, 29^.

**Figure 2.**
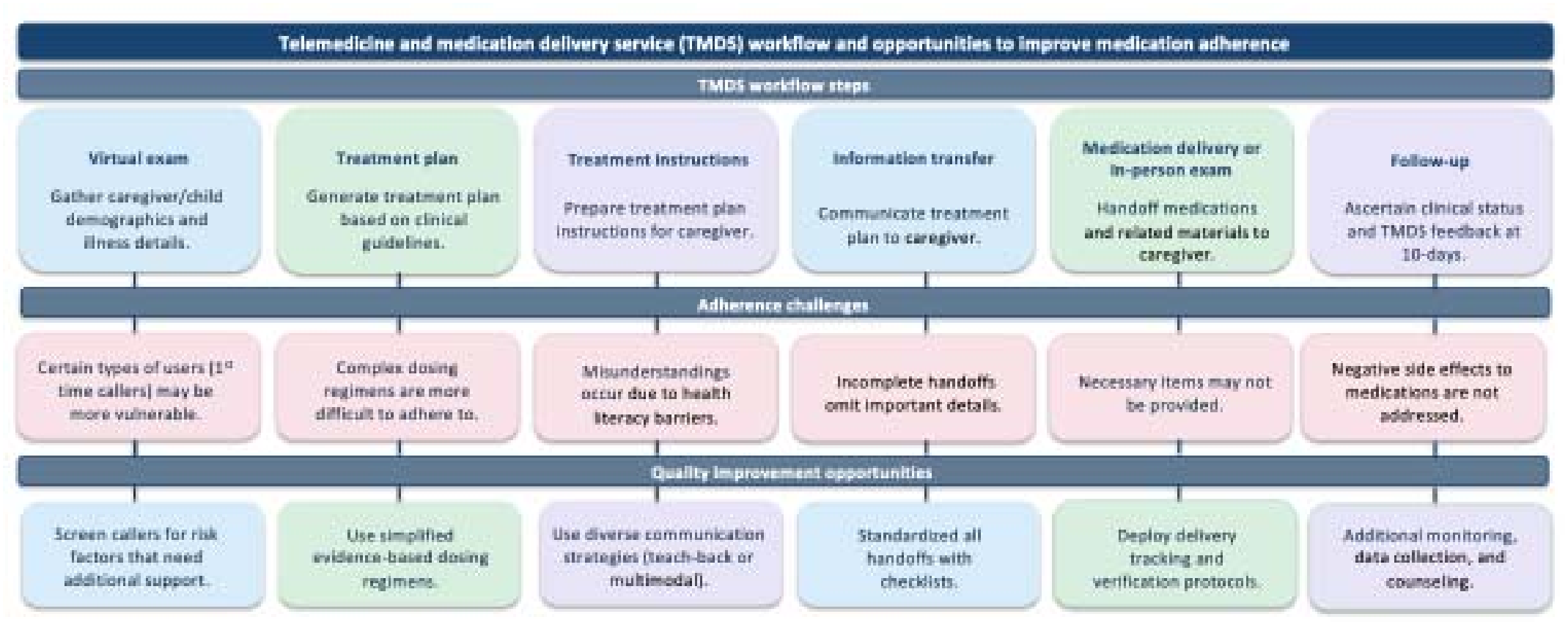
Telemedicine and medication delivery service (TMDS) workflow and opportunities for quality improvement. The workflow is presented from the perspective of the TMDS, with each process described alongside potential challenges to treatment adherence and corresponding opportunities for quality improvement.

The inferential analyses focused on identifying factors associated with non-adherence using methods that adjusted for multiple study limitations. In these exploratory analyses, we tested several hypotheses. First, we hypothesized that in-person treatment plan handoffs would be associated with higher adherence than virtual handoffs. The statistical analyses did not support this hypothesis. For example, in-person handoffs for antibiotics were associated with a statistically significant lower odds of correct implementation compared to a virtual hand-off. This finding needs to be further evaluated and if validated may reveal that a less structured in-person hand-off has weaknesses compared to a more protocolized virtual handoff process. Second, we hypothesized that there would be actionable factors at the level of the virtual exam at the call center associated with non-adherence. The analyses found few factors associated with both adherence outcomes (initiation and implementation) across treatment plan types. Rather, associations were largely specific to individual treatment plans or a single adherence domain. Possible explanations for not identifying factors shared across treatment plans includes low sample sizes for some treatment plans and potentially behavioral differences in how caregivers approach different treatment plans. Among the significant findings, lower level of caregiver education was associated with reduced antibiotic and ORS implementation. Older child age was associated with decreased initiation of ORS and worse implementation of antibiotics. These findings are consistent with the literature^30, 31^. A practical approach to apply these results might be to develop tools that allow providers to screen for factors that pose a risk for non-adherence (e.g., age of patient, first-time caller). The screening tool could be agnostic to treatment plan for simplicity or specific to a situation where the risk is high.

The findings of this study should be viewed within the context of the following limitations. First, adherence outcomes were assessed through caregiver self-report, which could result in response or recall bias. Additionally, the caregiver who participated in the adherence evaluation may not have been the same caregiver who received the treatment plan instructions. Second, some participants had prior experience with TMDS treatment plans, which represents a confounding factor for aspects of the study and was not adjusted for given the limited sample sizes. Third, due to logistical constraints caregiver knowledge and demonstration of key implementation components were used as proxies for implementation and persistence. Finally, several variables included in the inferential analyses had small sample sizes and the analyses did not account for multiple comparisons. These and other factors limit the ability to draw definitive conclusions regarding factors associated with non-adherence. Despite these limitations, the findings are important and offer a pathway for our team to improve the TMDS service in Haiti and for other teams providing telemedicine services to improve access to clinical care. Areas of future research include evaluating the severity of incorrect medication implementation using the Harm Associated with Medication Error Classification^32^ and assess whether receiving multiple treatment plans affects adherence.

## CONCLUSIONS

This study found that while TMDS treatment plan handoffs were generally successfully initiated, targeted improvements in communication, workflow, and addressing higher risk situations will improve the subsequent steps of treatment plan implementation and persistence. The details of these insights are actionable for our TMDS and similar services providing virtual healthcare. in low-resource settings.

## ABBREVIATIONS

TMDS: Telemedicine and medication delivery service
LMIC: Low- and middle-income country
WHO: World Health Organization
MACO: Medication adherence context and outcomes
HBM: Health belief model
INACT-H: Improving nighttime access to care and treatment-Haiti
ORS: Oral rehydration solution
CR: Clinical researchers
IQRs: Interquartile ranges
aOR: adjusted odds ratio
95% CI: 95% confidence interval

## SUPPLEMENTARY MATERIALS

Additional File 1. PDF. Supplementary tables.

## DECLARATIONS

### Ethics approval and consent

This study was reviewed and approved by the University of Florida Institutional Review Board (202002693) as well as the Comité National de Bioéthique (National Bioethics Committee of Haiti; Ref2021-11) and was conducted in compliance with the Helsinki Declaration. All adult caregiver participants provided written informed consent prior to enrollment.

### Consent for publication

Not applicable

### Availability of data and materials

The dataset is available from the corresponding author on reasonable request.

### Authors’ contributions

Conceptualization: MBK, EJN

Implementation of the study: MBK, YC, JRB, LE, CB, EJN

Statistical analyses and visualizations: MBK, BJB

Funding acquisition: EJN

Supervision: MBK, JRB, LE, VMB, CB, EJN

Writing – original draft: MBK, BJB, EJN

Writing – review & editing: MBK, YC, JRB, LE, VMB, CB, BJB, EJN

All authors read and approved the final manuscript.

## Acknowledgements

We would like to thank the study participants and TMDS staff for their integral roles in this study. We are also grateful to the administrators and advisors at the University of Florida whose contributions facilitated this work.

