## Additional File for "Medication adherence at a telemedicine and medication delivery service in Haiti: A pragmatic cross-sectional observational study"

### Table of Contents



Table of Contents ... 1

Part A ... 3

- Table 1A. Adherence to treatment plans for systemic bacterial infection (liquid oral antibiotics) and contextual determinants ... 3
- Table 2A. Adherence to treatment plans for fever (paracetamol liquid) and contextual determinants ... 4
- Table 3A. Adherence to treatment plans for fever (paracetamol tablets) and contextual determinants ... 4
- Table 4A. Adherence to treatment plans for dehydration (ORS, oral rehydration solution) and contextual factors ... 5
- Table 5A. Adherence to treatment plans for skin problems (topical creams) and contextual factors ... 6
- Table 6A. Adherence to treatment plans for supportive care with zinc for diarrhea and contextual factors ... 7
- Table 7A. Adherence to treatment plans for scabies (benzyl benzoate) and contextual factors ... 8
- Table 8A. Adherence to treatment plans for emesis or nausea (ondansetron) and contextual factors ... 9
- Table 9A. Adherence to treatment plans for oral fungal infection (nystatin) and contextual factors ... 10

Part B ... 11

- Table 1B. Caregiver characteristics associated with initiation of oral antibiotics: univariable analysis ... 11
- Table 2B. Caregiver characteristics associated with correct implementation of oral antibiotics: univariable analysis ... 12
- Table 3B. Caregiver characteristics associate with initiation of oral rehydration solution (ORS): univariable analysis ... 13
- Table 4B. Caregiver characteristics associated with correct implementation of oral rehydration solution (ORS): univariable analysis ... 14
- Table 5B. Caregiver characteristics associated with initiation of liquid paracetamol: univariable analysis ... 15
- Table 6B. Caregiver characteristics associated with correct implementation of liquid paracetamol: univariable analysis ... 16
- Table 7B. Child and visit characteristics associated with initiation of oral antibiotics: univariable analysis ... 17
- Table 8B. Child and visit characteristics and correct implementation of oral antibiotics: univariable analysis ... 18
- Table 9B. Child and visit characteristics associated with initiation of oral rehydration solution (ORS): univariable analysis ... 19
- Table 10B. Child and visit characteristics associated with correct implementation of oral rehydration solution (ORS): univariable analysis ... 20
- Table 11B. Child and visit characteristics associated with initiation of liquid paracetamol: univariable analysis ... 21

Table 12B. Child and visit characteristics associated with correct implementation of liquid paracetamol: univariable analysis ... 22

Table 13B. Caregiver characteristics associated with initiation of oral antibiotics: multivariable analysis ... 23

Table 14B. Caregiver characteristics associated with correct implementation of oral antibiotics: multivariable analysis ... 24

Table 15B. Caregiver characteristics associated with initiation of oral rehydration solution (ORS): multivariable analysis ... 25

Table 16B. Caregiver characteristics associated with correct implementation of oral rehydration solution (ORS): multivariable analysis ... 26

Table 17B. Caregiver characteristics associated with initiation of liquid paracetamol: multivariable analysis ... 27

Table 18B. Caregiver characteristics associated with correct implementation of liquid paracetamol: multivariable analysis ... 28

Table 19B. Child and visit characteristics associated with initiation of oral antibiotics: multivariable analysis ... 29

Table 20B. Child and visit characteristics associated with correct implementation of oral antibiotics: multivariable analysis ... 30

Table 21B. Child and visit characteristics associated with initiation of oral rehydration solution (ORS): multivariable analysis ... 31

Table 22B. Child and visit characteristics associated with correct implementation of oral rehydration solution (ORS): multivariable analysis ... 32

Table 23B. Child and visit characteristics associated with initiation of liquid paracetamol: multivariable analysis ... 33

Table 24B. Child and visit characteristics associated with correct implementation of liquid paracetamol: multivariable analysis ... 34

### Part A

#### Table 1A. Adherence to treatment plans for systemic bacterial infection (liquid oral antibiotics) and contextual determinants

(N = 139 instances)

| Adherence component | Evaluation metric | *n* (%) | Comments |
| --- | --- | --- | --- |
| **Initiation** | Administered ≥ 1 dose of antibiotic | 130 (94) | |
| **Implementation** | Recalled or demonstrated all implementation steps correctly | 103 (76) | |
| | Components of correct implementation | | |
| | Reconstituted correctly[a] | 122 (95) | |
| | Bottle shaken adequately | 126 (93) | *4 missing* |
| | Measured the correct dose | 124 (93) | *6 missing* |
| | Knew dosing regimen (doses per day) | 107 (80) | *5 missing* |
| **Persistence** | Knew the duration in days | 107 (77) | |
| **Discontinuation** | Responded they could stop administering antibiotics once child was no longer sick | 55 (40) | |
| **Experience** | Have administered an oral antibiotic previously | 71 (51) | *1 missing* |
| **Communication** | Confirmed that instructions from TMDS staff were understood | 137 (99) | *1 missing* |

[a] Antibiotics for 11 treatment plans did not require reconstitution.

#### Table 2A. Adherence to treatment plans for fever (paracetamol liquid) and contextual determinants

(N = 141 instances)

| Adherence component | Evaluation metric | n (%) | Comments |
|---|---|---|---|
| **Initiation** | Administered ≥ 1 dose of paracetamol | 127 (91) | *1 missing* |
| **Implementation** | Recalled or demonstrated all implementation steps correctly | 100 (75) | *7 missing* |
| | Components of correct implementation | | |
| | Poured correct dose (measuring cup pre-marked) | 127 (97) | *7 missing* |
| | Knew as-needed indication (fever) and/or dosing regimen (doses per day) | 109 (77) | |
| **Persistence** | Not applicable | — | |
| **Experience** | Have administered oral paracetamol previously | 114 (81) | |
| **Communication** | Confirmed that instructions from TMDS staff were understood | 138 (98) | |

#### Table 3A. Adherence to treatment plans for fever (paracetamol tablets) and contextual determinants

(N = 13 instances)

| Adherence component | Evaluation metric | n (%) |
|---|---|---|
| **Initiation** | Administered ≥ 1 dose | 13 (100) |
| **Implementation** | Recalled or demonstrated all implementation steps correctly | 7 (54) |
| | Components of correct implementation | |
| | Knew correct dose | 13 (100) |
| | Knew correct dosing regimen (doses per day) | 7 (54) |
| **Persistence** | Not applicable | — |
| **Experience** | Have administered paracetamol tablets previously | 11 (85) |
| **Communication** | Confirmed that instructions from TMDS staff were understood | 13 (100) |

#### Table 4A. Adherence to treatment plans for dehydration (ORS, oral rehydration solution) and contextual factors

(N = 208 instances)

| Adherence component | Evaluation metric | n (%) | Comments |
| --- | --- | --- | --- |
| **Initiation** | Prepared and administered ORS[a] | 150 (73) | *2 missing* |
| **Implementation** | Demonstrated or recalled all implementation steps correctly | 151 (74) | *4 missing* |
| | Components of correct implementation | | |
| | Adjusted water volume (poured out 200ml) | 174 (84) | *1 missing* |
| | Added 2 bottles of water to pitcher[b] | 177 (85) | *3 missing* |
| | Emptied contents of 1 ORS packet into pitcher[b] | 176 (85) | *1 missing* |
| | Stirred mixture | 194 (95) | *4 missing* |
| | Knew indication and approach for use (emesis/diarrhea/dehydration) | 206 (99) | |
| **Persistence** | Recalled prepared ORS can be stored up to 8 hours | 113 (56) | *5 missing* |
| **Experience** | Have administered ORS previously | 113 (55) | *1 missing* |
| **Communication** | Confirmed that instructions from TMDS staff were understood | 197 (95) | *1 missing* |

*a. ORS was provided to prevent as well as treat dehydration.*

*b. 1 bottle with 1/2 packet of ORS was also considered correct implementation.*

#### Table 5A. Adherence to treatment plans for skin problems (topical creams) and contextual factors

(N = 26 instances)

| Adherence component | Evaluation metric | n (%) | Comments |
|---|---|---|---|
| **Initiation** | Applied ≥ 1 application | 22 (88) | *1 missing* |
| **Implementation** | Not applicable | — | |
| **Persistence** | Not applicable | — | |
| **Experience** | Have administered topical creams previously | 6 (24) | |
| **Communication** | Confirmed that instructions from TMDS staff were understood | 24 (96) | |

#### Table 6A. Adherence to treatment plans for supportive care with zinc for diarrhea and contextual factors

(N = 51 instances)

| Adherence component | Evaluation metric | n (%) | Comments |
| --- | --- | --- | --- |
| **Initiation** | Administered ≥ 1 dose of zinc | 41 (82) | *1 missing* |
| **Implementation** | Recalled or demonstrated all implementation steps correctly | 43 (88) | *2 missing* |
| | Components of correct implementation | | |
| | Knew to crush zinc tablet | 44 (90) | *2 missing* |
| | Knew to dissolve crushed zinc in water | 45 (92) | *2 missing* |
| | Knew correct dose (entire solution) | 46 (94) | *2 missing* |
| **Persistence** | Knew correct duration (10 days) | 30 (59) | |
| **Experience** | Have administered zinc previously | 6 (12) | |
| **Communication** | Confirmed that instructions from TMDS staff were understood | 48 (94) | |

### Table 7A. Adherence to treatment plans for scabies (benzyl benzoate) and contextual factors

(N = 42 instances)

| Adherence component | Evaluation metric | n (%) |
| --- | --- | --- |
| **Initiation** | Applied ≥ 1 application | 26 (63) |
| **Implementation** | Recalled or demonstrated all implementation steps correctly | 23 (56) |
| | Components of correct implementation | |
| | Apply solution before bedtime | 34 (83) |
| | Apply solution to entire body from the neck down | 39 (95) |
| | Avoid the face | 39 (95) |
| | Rinse solution off the following morning | 29 (71) |
| **Persistence** | Knew to repeat after 7 days | 30 (73) |
| **Experience** | Have administered benzyl benzoate previously | 16 (39) |
| **Communication** | Confirmed that instructions from TMDS staff were understood | 40 (98) |

#### Table 8A. Adherence to treatment plans for emesis or nausea (ondansetron) and contextual factors

(N=10 instances)

| Adherence component | Evaluation metric | n (%) |
|---|---|---|
| **Initiation** | Administered 1 dose | 10 (100) |
| **Implementation** | Placed pill under child's tongue to dissolve | 10 (100) |
| **Persistence** | Not applicable | — |
| **Experience** | Have administered ondansetron previously | 1 (10) |
| **Communication** | Confirmed that instructions from TMDS staff were understood | 10 (100) |

#### Table 9A. Adherence to treatment plans for oral fungal infection (nystatin) and contextual factors

(N= 11 instances)

| Adherence component | Evaluation metric | n (%) |
| --- | --- | --- |
| **Initiation** | Administered ≥ 1 dose | 10 (91) |
| **Implementation** | Recalled all implementation steps correctly | 10 (91) |
| | Components of correct implementation | |
| | Knew correct dose | 10 (91) |
| | Knew correct frequency (up to 4x per day) | 11 (100) |
| **Persistence** | Correct duration (until resolution) | 6 (55) |
| **Experience** | Have administered nystatin previously | 2 (18) |
| **Communication** | Confirmed that instructions from TMDS staff were understood | 10 (91) |

### Part B

#### Table 1B. Caregiver characteristics associated with initiation of oral antibiotics: univariable analysis

| Characteristic | **Total<br>N = 139** | **Initiated antibiotics<br>n = 130** | **Did not initiate antibiotics<br>n = 9** | ***p*-value**[a] |
| --- | --- | --- | --- | --- |
| Caregiver age, years | 28 (24, 34) | 28 (24, 34) | 29 (25, 33) | 0.71 |
| **Caregiver sex** | | | | 0.42 |
| Female | 131 | 123 (94%) | 8 (6%) | |
| Male | 8 | 7 (88%) | 1 (13%) | |
| **Relationship to child** | | | | 0.03 |
| Parent | 120 | 114 (95%) | 6 (5%) | |
| Aunt or uncle | 14 | 13 (93%) | 1 (7%) | |
| Other | 5 | 3 (60%) | 2 (40%) | |
| **Level of education** | | | | 0.95 |
| No education | 17 | 16 (94%) | 1 (6%) | |
| Below primary | 32 | 29 (91%) | 3 (9%) | |
| Did not finish secondary | 71 | 67 (94%) | 4 (6%) | |
| Finished secondary or higher | 18 | 17 (94%) | 1 (6%) | |
| **Primary source of income** | | | | > 0.99 |
| No income | 29 | 27 (93%) | 2 (7%) | |
| Commerce or moto taxi | 85 | 79 (93%) | 6 (7%) | |
| Salaried employee | 13 | 12 (92%) | 1 (8%) | |
| Other | 12 | 12 (100%) | 0 (0%) | |
| **Primary method of transportation** | | | | 0.59 |
| Informal (walk or bike) | 51 | 46 (90%) | 5 (10%) | |
| Public transportation | 26 | 24 (92%) | 2 (8%) | |
| Moto taxi | 55 | 53 (96%) | 2 (4%) | |
| Private vehicle or motorcycle | 7 | 7 (100%) | 0 (0%) | |

[a] Wilcoxon rank-sum test for *caregiver age, years* and Fisher’s exact test for all other comparisons.

### Table 2B. Caregiver characteristics associated with correct implementation of oral antibiotics: univariable analysis

| Characteristic | Overall<br>N = 136 | Implemented antibiotics correctly<br>N = 103 | Did not implement antibiotics correctly<br>N = 33 | *p*-value[a] |
|---|---|---|---|---|
| Caregiver age, years | 28 (24, 34) | 28 (24, 34) | 29 (24, 33) | 0.85 |
| **Caregiver sex** | | | | > 0.99 |
| Female | 128 | 97 (76%) | 31 (24%) | |
| Male | 8 | 6 (75%) | 2 (25%) | |
| **Relationship to child** | | | | 0.79 |
| Parent | 118 | 88 (75%) | 30 (25%) | |
| Aunt or uncle | 14 | 11 (79%) | 3 (21%) | |
| Other | 4 | 4 (100%) | 0 (0%) | |
| **Level of education** | | | | 0.04 |
| No education | 17 | 8 (47%) | 9 (53%) | |
| Below primary | 31 | 23 (74%) | 8 (26%) | |
| Did not finish secondary | 69 | 56 (81%) | 13 (19%) | |
| Finished secondary or higher | 18 | 15 (83%) | 3 (17%) | |
| **Primary source of income** | | | | 0.49 |
| No income | 28 | 20 (71%) | 8 (29%) | |
| Commerce or moto taxi | 84 | 64 (76%) | 20 (24%) | |
| Salaried employee | 12 | 11 (92%) | 1 (8%) | |
| Other | 12 | 8 (67%) | 4 (33%) | |
| **Primary method of transportation** | | | | 0.08 |
| Informal (walk or bike) | 50 | 32 (64%) | 18 (36%) | |
| Public transportation | 26 | 21 (81%) | 5 (19%) | |
| Moto taxi | 53 | 45 (85%) | 8 (15%) | |
| Private vehicle or motorcycle | 7 | 5 (71%) | 2 (29%) | |

[a] Wilcoxon rank-sum test for *caregiver age, years* and Fisher’s exact test for all other comparisons.

### Table 3B. Caregiver characteristics associate with initiation of oral rehydration solution (ORS): univariable analysis

| Characteristic | Overall<br>N = 206 | Initiated ORS<br>N = 150 | Did not initiate ORS<br>N = 56 | *p*-value[a] |
| --- | --- | --- | --- | --- |
| Caregiver age, years | 28 (24, 35) | 28 (24, 35) | 29 (25, 34) | 0.55 |
| **Caregiver sex** | | | | 0.73 |
| Female | 195 | 141 (72%) | 54 (28%) | |
| Male | 11 | 9 (82%) | 2 (18%) | |
| **Relationship to child** | | | | > 0.99 |
| Parent | 180 | 130 (72%) | 50 (28%) | |
| Aunt or uncle | 17 | 13 (76%) | 4 (24%) | |
| Other | 9 | 7 (78%) | 2 (22%) | |
| **Level of education** | | | | 0.51 |
| No education | 29 | 21 (72%) | 8 (28%) | |
| Below primary | 47 | 31 (66%) | 16 (34%) | |
| Did not finish secondary | 108 | 83 (77%) | 25 (23%) | |
| Finished secondary or higher | 22 | 15 (68%) | 7 (32%) | |
| **Primary source of income** | | | | 0.74 |
| No income | 47 | 34 (72%) | 13 (28%) | |
| Commerce or moto taxi | 127 | 90 (71%) | 37 (29%) | |
| Salaried employee | 18 | 14 (78%) | 4 (22%) | |
| Other | 14 | 12 (86%) | 2 (14%) | |
| **Primary method of transportation** | | | | 0.58 |
| Informal (walk or bike) | 78 | 60 (77%) | 18 (23%) | |
| Public transportation | 43 | 31 (72%) | 12 (28%) | |
| Moto taxi | 74 | 50 (68%) | 24 (32%) | |
| Private vehicle or motorcycle | 11 | 9 (82%) | 2 (18%) | |

[a] Wilcoxon rank-sum test for *caregiver age, years* and Fisher’s exact test for all other comparisons.

#### Table 4B. Caregiver characteristics associated with correct implementation of oral rehydration solution (ORS): univariable analysis

| Characteristic | Overall<br>N = 204 | Implemented ORS correctly<br>N = 151 | Did not implement ORS correctly<br>N = 53 | *p*-value[a] |
|---|---|---|---|---|
| Caregiver age, years | 28 (24, 35) | 29 (24, 35) | 28 (25, 33) | 0.53 |
| **Caregiver sex** | | | | 0.48 |
| Female | 193 | 144 (75%) | 49 (25%) | |
| Male | 11 | 7 (64%) | 4 (36%) | |
| **Relationship to child** | | | | 0.65 |
| Parent | 179 | 134 (75%) | 45 (25%) | |
| Aunt or uncle | 16 | 11 (69%) | 5 (31%) | |
| Other | 9 | 6 (67%) | 3 (33%) | |
| **Level of education** | | | | 0.27 |
| No education | 28 | 17 (61%) | 11 (39%) | |
| Below primary | 48 | 35 (73%) | 13 (27%) | |
| Did not finish secondary | 108 | 82 (76%) | 26 (24%) | |
| Finished secondary or higher | 20 | 17 (85%) | 3 (15%) | |
| **Primary source of income** | | | | 0.13 |
| No income | 46 | 28 (61%) | 18 (39%) | |
| Commerce or moto taxi | 126 | 97 (77%) | 29 (23%) | |
| Salaried employee | 17 | 13 (76%) | 4 (24%) | |
| Other | 15 | 13 (87%) | 2 (13%) | |
| **Primary method of transportation** | | | | 0.83 |
| Informal (walk or bike) | 78 | 56 (72%) | 22 (28%) | |
| Public transportation | 43 | 34 (79%) | 9 (21%) | |
| Moto taxi | 73 | 54 (74%) | 19 (26%) | |
| Private vehicle or motorcycle | 10 | 7 (70%) | 3 (30%) | |

[a] Wilcoxon rank-sum test for *caregiver age, years* and Fisher’s exact test for all other comparisons.

#### Table 5B. Caregiver characteristics associated with initiation of liquid paracetamol: univariable analysis

| Characteristic | Overall<br>N = 140 | Initiated liquid paracetamol<br>N = 127 | Did not initiate liquid paracetamol<br>N = 13 | *p*-value[a] |
|---|---|---|---|---|
| Caregiver age, years | 29 (25, 35) | 29 (24, 36) | 30 (28, 34) | 0.60 |
| **Caregiver sex** | | | | > 0.99 |
| Female | 133 | 120 (90%) | 13 (10%) | |
| Male | 7 | 7 (100%) | 0 (0%) | |
| **Relationship to child** | | | | 0.78 |
| Parent | 123 | 110 (89%) | 13 (11%) | |
| Aunt or uncle | 10 | 10 (100%) | 0 (0%) | |
| Other | 6 | 6 (100%) | 0 (0%) | |
| **Level of education** | | | | 0.11 |
| No education | 18 | 15 (83%) | 3 (17%) | |
| Below primary | 30 | 25 (83%) | 5 (17%) | |
| Did not finish secondary | 72 | 67 (93%) | 5 (7%) | |
| Finished secondary or higher | 19 | 19 (100%) | 0 (0%) | |
| **Primary source of income** | | | | 0.69 |
| No income | 25 | 24 (96%) | 1 (4%) | |
| Commerce or moto taxi | 87 | 78 (90%) | 9 (10%) | |
| Salaried employee | 14 | 12 (86%) | 2 (14%) | |
| Other | 14 | 13 (93%) | 1 (7%) | |
| **Primary method of transportation** | | | | > 0.99 |
| Informal (walk or bike) | 48 | 43 (90%) | 5 (10%) | |
| Public transportation | 29 | 26 (90%) | 3 (10%) | |
| Moto taxi | 55 | 50 (91%) | 5 (9%) | |
| Private vehicle or motorcycle | 8 | 8 (100%) | 0 (0%) | |

[a] Wilcoxon rank-sum test for *caregiver age, years* and Fisher’s exact test for all other comparisons.

### Table 6B. Caregiver characteristics associated with correct implementation of liquid paracetamol: univariable analysis

| Characteristic | Overall<br>N = 134 | Implemented liquid paracetamol correctly<br>N = 100 | Did not implement liquid paracetamol correctly<br>N = 34 | *p*-value[a] |
| --- | --- | --- | --- | --- |
| Caregiver age, years | 29 (25, 35) | 29 (25, 35) | 30 (23, 35) | > 0.99 |
| **Caregiver sex** | | | | 0.07 |
| Female | 127 | 97 (76%) | 30 (24%) | |
| Male | 7 | 3 (43%) | 4 (57%) | |
| **Relationship to child** | | | | 0.72 |
| Parent | 117 | 88 (75%) | 29 (25%) | |
| Aunt or uncle | 10 | 7 (70%) | 3 (30%) | |
| Other | 6 | 4 (67%) | 2 (33%) | |
| **Level of education** | | | | 0.26 |
| No education | 18 | 11 (61%) | 7 (39%) | |
| Below primary | 29 | 21 (72%) | 8 (28%) | |
| Did not finish secondary | 67 | 50 (75%) | 17 (25%) | |
| Finished secondary or higher | 19 | 17 (89%) | 2 (11%) | |
| **Primary source of income** | | | | 0.10 |
| No income | 24 | 16 (67%) | 8 (33%) | |
| Commerce or moto taxi | 83 | 60 (72%) | 23 (28%) | |
| Salaried employee | 13 | 13 (100%) | 0 (0%) | |
| Other | 14 | 11 (79%) | 3 (21%) | |
| **Primary method of transportation** | | | | 0.23 |
| Informal (walk or bike) | 47 | 31 (66%) | 16 (34%) | |
| Public transportation | 26 | 21 (81%) | 5 (19%) | |
| Moto taxi | 52 | 42 (81%) | 10 (19%) | |
| Private vehicle or motorcycle | 9 | 6 (67%) | 3 (33%) | |

[a] Wilcoxon rank-sum test for *caregiver age, years* and Fisher’s exact test for all other comparisons.

#### Table 7B. Child and visit characteristics associated with initiation of oral antibiotics: univariable analysis

| Characteristic | Overall<br>N = 139 | Initiated antibiotics<br>N = 130 | Did not initiate antibiotics<br>N = 9 | *p*-value[a] |
|---|---|---|---|---|
| **Participant age** | | | | 0.41 |
| 2 months to <2 yrs | 71 | 68 (96%) | 3 (4%) | |
| 2 yrs to <5 yrs | 52 | 47 (90%) | 5 (10%) | |
| 5 yrs to 10 yrs | 15 | 14 (93%) | 1 (7%) | |
| **Participant sex** | | | | 0.17 |
| Female | 66 | 64 (97%) | 2 (3%) | |
| Male | 72 | 65 (90%) | 7 (10%) | |
| **Repeat TMDS[b] user** | | | | 0.45 |
| Yes | 40 | 39 (98%) | 1 (3%) | |
| No | 99 | 91 (92%) | 8 (8%) | |
| **Type of service** | | | | 0.11 |
| Medication delivery alone | 101 | 92 (91%) | 9 (9%) | |
| In-person exam with medication delivery | 38 | 38 (100%) | 0 (0%) | |
| **Systemic bacterial infection (oral antibiotics)** | | | | |
| Yes | 139 | 130 (94%) | 9 (6%) | |
| **Dehydration (ORS[c])** | | | | 0.41 |
| Yes | 109 | 103 (94%) | 6 (6%) | |
| No | 30 | 27 (90%) | 3 (10%) | |
| **Fever (paracetamol)** | | | | 0.28 |
| Yes | 99 | 94 (95%) | 5 (5%) | |
| No | 40 | 36 (90%) | 4 (10%) | |

[a] Wilcoxon rank-sum test for *caregiver age, years* and Fisher’s exact test for all other comparisons.
[b] TMDS = Telemedicine and medication delivery service
[c] ORS = Oral rehydration solution

#### Table 8B. Child and visit characteristics and correct implementation of oral antibiotics: univariable analysis

| Characteristic | Overall<br>N = 136 | Implemented antibiotics correctly<br>N = 103 | Did not implement antibiotics correctly<br>N = 33 | *p*-value[a] |
|---|---|---|---|---|
| **Participant age** | | | | 0.045 |
| 2 months to <2 yrs | 69 | 53 (77%) | 16 (23%) | |
| 2 yrs to <5 yrs | 52 | 43 (83%) | 9 (17%) | |
| 5 yrs to 10 yrs | 14 | 7 (50%) | 7 (50%) | |
| **Participant sex** | | | | 0.42 |
| Female | 64 | 51 (80%) | 13 (20%) | |
| Male | 71 | 52 (73%) | 19 (27%) | |
| **Repeat TMDS[b] user** | | | | 0.18 |
| Yes | 39 | 33 (85%) | 6 (15%) | |
| No | 97 | 70 (72%) | 27 (28%) | |
| **Type of service** | | | | 0.045 |
| Medication delivery alone | 98 | 79 (81%) | 19 (19%) | |
| In-person exam with medication delivery | 38 | 24 (63%) | 14 (37%) | |
| **Systemic bacterial infection (oral antibiotics)** | | | | |
| Yes | 136 | 103 (76%) | 33 (24%) | |
| **Dehydration (ORS)** | | | | > 0.99 |
| Yes | 108 | 82 (76%) | 26 (24%) | |
| No | 28 | 21 (75%) | 7 (25%) | |
| **Fever (paracetamol)** | | | | 0.38 |
| Yes | 98 | 72 (73%) | 26 (27%) | |
| No | 38 | 31 (82%) | 7 (18%) | |

[a] Wilcoxon rank-sum test for *caregiver age, years* and Fisher’s exact test for all other comparisons.
[b] TMDS = Telemedicine and medication delivery service

### Table 9B. Child and visit characteristics associated with initiation of oral rehydration solution (ORS): univariable analysis

| Characteristic | Overall<br>N = 206 | Initiated ORS<br>N = 150 | Did not initiate ORS<br>N = 56 | *p*-value[a] |
| --- | --- | --- | --- | --- |
| **Participant age** | | | | 0.007 |
| 2 months to <2 yrs | 102 | 84 (82%) | 18 (18%) | |
| 2 yrs to <5 yrs | 64 | 39 (61%) | 25 (39%) | |
| 5 yrs to 10 yrs | 38 | 26 (68%) | 12 (32%) | |
| **Participant sex** | | | | 0.43 |
| Female | 101 | 71 (70%) | 30 (30%) | |
| Male | 103 | 78 (76%) | 25 (24%) | |
| **Repeat TMDS[b] user** | | | | 0.60 |
| Yes | 54 | 41 (76%) | 13 (24%) | |
| No | 152 | 109 (72%) | 43 (28%) | |
| **Type of service** | | | | 0.86 |
| Medication delivery alone | 151 | 109 (72%) | 42 (28%) | |
| In-person exam with medication delivery | 55 | 41 (75%) | 14 (25%) | |
| **Systemic bacterial infection (oral antibiotics)** | | | | 0.64 |
| Yes | 108 | 77 (71%) | 31 (29%) | |
| No | 98 | 73 (74%) | 25 (26%) | |
| **Dehydration (ORS)** | | | | |
| Yes | 206 | 150 (73%) | 56 (27%) | |
| **Fever (paracetamol)** | | | | 0.87 |
| Yes | 125 | 90 (72%) | 35 (28%) | |
| No | 81 | 60 (74%) | 21 (26%) | |

[a] Wilcoxon rank-sum test for *caregiver age, years* and Fisher’s exact test for all other comparisons.
[b] TMDS = Telemedicine and medication delivery service

### Table 10B. Child and visit characteristics associated with correct implementation of oral rehydration solution (ORS): univariable analysis

| Characteristic | Overall<br>N = 204 | Implemented ORS correctly<br>N = 151 | Did not implement ORS correctly<br>N = 53 | *p*-value[a] |
|---|---|---|---|---|
| **Participant age** | | | | 0.65 |
| 2 months to <2 yrs | 100 | 75 (75%) | 25 (25%) | |
| 2 yrs to <5 yrs | 65 | 49 (75%) | 16 (25%) | |
| 5 yrs to 10 yrs | 37 | 25 (68%) | 12 (32%) | |
| **Participant sex** | | | | 0.75 |
| Female | 101 | 76 (75%) | 25 (25%) | |
| Male | 101 | 73 (72%) | 28 (28%) | |
| **Repeat TMDS[b] user** | | | | 0.86 |
| Yes | 53 | 40 (75%) | 13 (25%) | |
| No | 151 | 111 (74%) | 40 (26%) | |
| **Type of service** | | | | 0.15 |
| Medication delivery alone | 151 | 116 (77%) | 35 (23%) | |
| In-person exam with medication delivery | 53 | 35 (66%) | 18 (34%) | |
| **Systemic bacterial infection (oral antibiotics)** | | | | 0.11 |
| Yes | 105 | 83 (79%) | 22 (21%) | |
| No | 99 | 68 (69%) | 31 (31%) | |
| **Dehydration (ORS)** | | | | |
| Yes | 204 | 151 (74%) | 53 (26%) | |
| **Fever (paracetamol)** | | | | 0.049 |
| Yes | 125 | 99 (79%) | 26 (21%) | |
| No | 79 | 52 (66%) | 27 (34%) | |

[a] Wilcoxon rank-sum test for *caregiver age, years* and Fisher’s exact test for all other comparisons.
[b] TMDS = Telemedicine and medication delivery service

### Table 11B. Child and visit characteristics associated with initiation of liquid paracetamol: univariable analysis

| Characteristic | Overall<br>N = 140 | Initiated liquid paracetamol<br>N = 127 | Did not initiate liquid paracetamol<br>N = 13 | *p*-value[a] |
| --- | --- | --- | --- | --- |
| **Participant age** | | | | 0.70 |
| 2 months to <2 yrs | 73 | 67 (92%) | 6 (8%) | |
| 2 yrs to <5 yrs | 48 | 42 (88%) | 6 (13%) | |
| 5 yrs to 10 yrs | 17 | 16 (94%) | 1 (6%) | |
| **Participant sex** | | | | 0.25 |
| Female | 65 | 61 (94%) | 4 (6%) | |
| Male | 73 | 64 (88%) | 9 (12%) | |
| **Repeat TMDS[b] user** | | | | 0.02 |
| Yes | 37 | 37 (100%) | 0 (0%) | |
| No | 103 | 90 (87%) | 13 (13%) | |
| **Type of service** | | | | 0.51 |
| Medication delivery alone | 102 | 91 (89%) | 11 (11%) | |
| In-person exam with medication delivery | 38 | 36 (95%) | 2 (5%) | |
| **Systemic bacterial infection (oral antibiotics)** | | | | > 0.99 |
| Yes | 99 | 90 (91%) | 9 (9%) | |
| No | 41 | 37 (90%) | 4 (10%) | |
| **Dehydration (ORS[c])** | | | | > 0.99 |
| Yes | 126 | 114 (90%) | 12 (10%) | |
| No | 14 | 13 (93%) | 1 (7%) | |
| **Fever (paracetamol)** | | | | |
| Yes | 140 | 127 (91%) | 13 (9%) | |

[a] Wilcoxon rank-sum test for *caregiver age, years* and Fisher’s exact test for all other comparisons.
[b] TMDS = Telemedicine and medication delivery service
[c] ORS = Oral rehydration solution

#### Table 12B. Child and visit characteristics associated with correct implementation of liquid paracetamol: univariable analysis

| Characteristic | Overall<br>N = 134 | Implemented liquid paracetamol correctly<br>N = 100 | Did not implement liquid paracetamol correctly<br>N = 34 | *p*-value[a] |
| --- | --- | --- | --- | --- |
| **Participant age** | | | | 0.63 |
| 2 months to <2 yrs | 70 | 52 (74%) | 18 (26%) | |
| 2 yrs to <5 yrs | 47 | 37 (79%) | 10 (21%) | |
| 5 yrs to 10 yrs | 15 | 10 (67%) | 5 (33%) | |
| **Participant sex** | | | | 0.69 |
| Female | 63 | 46 (73%) | 17 (27%) | |
| Male | 69 | 53 (77%) | 16 (23%) | |
| **Repeat TMDS[b] user** | | | | 0.11 |
| Yes | 35 | 30 (86%) | 5 (14%) | |
| No | 99 | 70 (71%) | 29 (29%) | |
| **Type of service** | | | | 0.28 |
| Medication delivery alone | 96 | 69 (72%) | 27 (28%) | |
| In-person exam with medication delivery | 38 | 31 (82%) | 7 (18%) | |
| **Systemic bacterial infection (oral antibiotics)** | | | | 0.83 |
| Yes | 95 | 70 (74%) | 25 (26%) | |
| No | 39 | 30 (77%) | 9 (23%) | |
| **Dehydration (ORS)[c]** | | | | 0.75 |
| Yes | 120 | 90 (75%) | 30 (25%) | |
| No | 14 | 10 (71%) | 4 (29%) | |
| **Fever (paracetamol)** | | | | |
| Yes | 134 | 100 (75%) | 34 (25%) | |

[a] Wilcoxon rank-sum test for *caregiver age, years* and Fisher’s exact test for all other comparisons.
[b] TMDS = Telemedicine and medication delivery service
[c] ORS = Oral rehydration solution

### Table 13B. Caregiver characteristics associated with initiation of oral antibiotics: multivariable analysis

| Characteristic | Adjusted OR[a] | 95% CI[b] | *p*-value |
| --- | --- | --- | --- |
| Caregiver age, years | 1.01 | 0.91, 1.11 | 0.91 |
| **Caregiver sex** | | | |
| *Female (reference)* | | | |
| Male | 0.07 | 0.00, 1.99 | 0.08 |
| **Relationship to child** | | | |
| *Parent (reference)* | | | |
| Aunt or uncle | 0.61 | 0.05, 15.20 | 0.71 |
| Other | 0.06 | 0.00, 0.75 | 0.02 |
| **Level of education** | | | |
| *No education (reference)* | | | |
| Below primary | 0.69 | 0.03, 7.94 | 0.78 |
| Did not finish secondary | 1.11 | 0.04, 15.30 | 0.94 |
| Finished secondary or higher | 0.47 | 0.01, 21.40 | 0.67 |
| **Primary source of income** | | | |
| *No income (reference)* | | | |
| Commerce or moto taxi | 0.56 | 0.05, 3.85 | 0.58 |
| Salaried employee | 0.48 | 0.02, 21.60 | 0.67 |
| Other | Not estimable | | |
| **Primary method of transportation** | | | |
| *Informal (walk or bike) (reference)* | | | |
| Public transportation | 0.97 | 0.13, 10.20 | 0.98 |
| Moto taxi | 4.24 | 0.54, 50.30 | 0.20 |
| Private vehicle or motorcycle | Not estimable | | |

[a] OR = Odds ratio
[b] 95% CI = 95% Confidence interval

### Table 14B. Caregiver characteristics associated with correct implementation of oral antibiotics: multivariable analysis

| Characteristic | Adjusted OR[a] | 95% CI[b] | *p*-value |
|---|---|---|---|
| Caregiver age, years | 0.99 | 0.92, 1.06 | 0.72 |
| **Caregiver sex** | | | |
| *Female (reference)* | | | |
| Male | 1.25 | 0.17, 14.10 | 0.84 |
| **Relationship to child** | | | |
| *Parent (reference)* | | | |
| Aunt or uncle | 1.09 | 0.23, 6.65 | 0.92 |
| Other | Not estimable | | |
| **Level of education** | | | |
| *No education (reference)* | | | |
| Below primary | 3.21 | 0.82, 13.40 | 0.10 |
| Did not finish secondary | 4.03 | 1.06, 16.10 | 0.04 |
| Finished secondary or higher | 2.71 | 0.40, 20.90 | 0.31 |
| **Primary source of income** | | | |
| *No income (reference)* | | | |
| Commerce or moto taxi | 1.25 | 0.40, 3.69 | 0.70 |
| Salaried employee | 6.56 | 0.71, 153.00 | 0.14 |
| Other | 0.58 | 0.08, 4.36 | 0.58 |
| **Primary method of transportation** | | | |
| *Informal (walk or bike) (reference)* | | | |
| Public transportation | 1.71 | 0.52, 6.31 | 0.39 |
| Moto taxi | 2.70 | 0.90, 8.68 | 0.08 |
| Private vehicle or motorcycle | 0.97 | 0.13, 9.60 | 0.98 |

[a] OR = Odds ratio
[b] 95% CI = 95% Confidence interval
[c] TMDS = Telemedicine and medication delivery service

#### Table 15B. Caregiver characteristics associated with initiation of oral rehydration solution (ORS): multivariable analysis

| Characteristic | Adjusted OR[a] | 95% CI[b] | *p*-value |
| --- | --- | --- | --- |
| Caregiver age, years | 0.98 | 0.93, 1.03 | 0.34 |
| **Caregiver sex** | | | |
| *Female (reference)* | | | |
| Male | 1.07 | 0.19, 8.51 | 0.95 |
| **Relationship to child** | | | |
| *Parent (reference)* | | | |
| Aunt or uncle | 1.59 | 0.49, 6.31 | 0.47 |
| Other | 1.74 | 0.37, 12.90 | 0.53 |
| **Level of education** | | | |
| *No education (reference)* | | | |
| Below primary | 0.76 | 0.25, 2.25 | 0.63 |
| Did not finish secondary | 1.31 | 0.44, 3.70 | 0.61 |
| Finished secondary or higher | 0.74 | 0.18, 3.04 | 0.67 |
| **Primary source of income** | | | |
| *No income (reference)* | | | |
| Commerce or moto taxi | 1.18 | 0.51, 2.67 | 0.69 |
| Salaried employee | 2.14 | 0.50, 10.90 | 0.33 |
| Other | 3.07 | 0.55, 26.10 | 0.24 |
| **Primary method of transportation** | | | |
| *Informal (walk or bike) (reference)* | | | |
| Public transportation | 0.65 | 0.26, 1.65 | 0.36 |
| Moto taxi | 0.51 | 0.23, 1.13 | 0.10 |
| Private vehicle or motorcycle | 1.33 | 0.25, 10.80 | 0.76 |

[a] OR = Odds ratio
[b] 95% CI = 95% Confidence interval

### Table 16B. Caregiver characteristics associated with correct implementation of oral rehydration solution (ORS): multivariable analysis

| Characteristic | Adjusted OR[a] | 95% CI[b] | *p*-value |
| --- | --- | --- | --- |
| Caregiver age, years | 1.00 | 0.96, 1.05 | 0.92 |
| **Caregiver sex** | | | |
| *Female (reference)* | | | |
| Male | 0.19 | 0.03, 1.08 | 0.06 |
| **Relationship to child** | | | |
| *Parent (reference)* | | | |
| Aunt or uncle | 0.65 | 0.20, 2.43 | 0.50 |
| Other | 0.66 | 0.15, 3.62 | 0.60 |
| **Level of education** | | | |
| *No education (reference)* | | | |
| Below primary | 2.01 | 0.68, 6.06 | 0.21 |
| Did not finish secondary | 2.50 | 0.89, 7.12 | 0.08 |
| Finished secondary or higher | 6.98 | 1.39, 47.10 | 0.03 |
| **Primary source of income** | | | |
| *No income (reference)* | | | |
| Commerce or moto taxi | 2.54 | 1.12, 5.80 | 0.03 |
| Salaried employee | 1.87 | 0.43, 9.35 | 0.42 |
| Other | 11.30 | 1.78, 119.00 | 0.02 |
| **Primary method of transportation** | | | |
| *Informal (walk or bike) (reference)* | | | |
| Public transportation | 0.99 | 0.38, 2.67 | > 0.99 |
| Moto taxi | 0.79 | 0.35, 1.80 | 0.58 |
| Private vehicle or motorcycle | 0.56 | 0.10, 3.63 | 0.51 |

[a] OR = Odds ratio
[b] 95% CI = 95% Confidence interval

#### Table 17B. Caregiver characteristics associated with initiation of liquid paracetamol: multivariable analysis

| Characteristic | Adjusted OR[a] | 95% CI[b] | *p*-value |
| --- | --- | --- | --- |
| Caregiver age, years | 0.98 | 0.88, 1.09 | 0.71 |
| **Caregiver sex** | | | |
| *Female (reference)* | | | |
| Male | Not estimable | | |
| **Relationship to child** | | | |
| *Parent (reference)* | | | |
| Aunt or uncle | Not estimable | | |
| Other | Not estimable | | |
| **Level of education** | | | |
| *No education (reference)* | | | |
| Below primary | 0.98 | 0.16, 5.56 | 0.99 |
| Did not finish secondary | 2.80 | 0.43, 17.50 | 0.27 |
| Finished secondary or higher | Not estimable | | |
| **Primary source of income** | | | |
| *No income (reference)* | | | |
| Commerce or moto taxi | 0.50 | 0.02, 3.72 | 0.56 |
| Salaried employee | 0.10 | 0.00, 1.60 | 0.11 |
| Other | 0.18 | 0.01, 5.84 | 0.28 |
| **Primary method of transportation** | | | |
| *Informal (walk or bike) (reference)* | | | |
| Public transportation | 0.76 | 0.13, 5.01 | 0.76 |
| Moto taxi | 0.74 | 0.16, 3.32 | 0.70 |
| Private vehicle or motorcycle | Not estimable | | > 0.99 |

[a] OR = Odds ratio
[b] 95% CI = 95% Confidence interval

#### Table 18B. Caregiver characteristics associated with correct implementation of liquid paracetamol: multivariable analysis

| Characteristic | Adjusted OR[a] | 95% CI[b] | *p*-value |
|---|---|---|---|
| Caregiver age, years | 1.01 | 0.94, 1.08 | 0.77 |
| **Caregiver sex** | | | |
| *Female (reference)* | | | |
| Male | Not estimable | | |
| **Relationship to child** | | | |
| *Parent (reference)* | | | |
| Aunt or uncle | 0.30 | 0.05, 1.84 | 0.17 |
| Other | 0.50 | 0.07, 4.64 | 0.51 |
| **Level of education** | | | |
| *No education (reference)* | | | |
| Below primary | 1.76 | 0.44, 7.07 | 0.42 |
| Did not finish secondary | 2.70 | 0.66, 11.30 | 0.17 |
| Finished secondary or higher | 5.42 | 0.75, 55.30 | 0.11 |
| **Primary source of income** | | | |
| *No income (reference)* | | | |
| Commerce or moto taxi | 1.49 | 0.47, 4.65 | 0.49 |
| Salaried employee | Not estimable | | |
| Other | Not estimable | | |
| **Primary method of transportation** | | | |
| *Informal (walk or bike) (reference)* | | | |
| Public transportation | 1.29 | 0.35, 5.18 | 0.71 |
| Moto taxi | 1.60 | 0.55, 4.80 | 0.39 |
| Private vehicle or motorcycle | 0.32 | 0.04, 2.49 | 0.26 |

[a] OR = Odds ratio
[b] 95% CI = 95% Confidence interval

### Table 19B. Child and visit characteristics associated with initiation of oral antibiotics: multivariable analysis

| Characteristic | Adjusted OR[a] | 95% CI[b] | *p*-value |
|---|---|---|---|
| **Child age** | | | |
| *2 months to <2 yrs (reference)* | | | |
| 2 yrs to <5 yrs | 0.39 | 0.07, 1.80 | 0.24 |
| 5 yrs to 10 yrs | 0.35 | 0.03, 8.45 | 0.43 |
| **Child sex** | | | |
| *Female (reference)* | | | |
| Male | 0.25 | 0.03, 1.14 | 0.10 |
| **Repeat TMDS[c] user** | | | |
| *Yes (reference)* | | | |
| No | 0.21 | 0.01, 1.34 | 0.17 |
| **Type of service** | | | |
| *Medication delivery alone (reference)* | | | |
| In-person exam with medication delivery | Not estimable | | |
| **Dehydration (ORS[d])** | | | |
| *Yes (reference)* | | | |
| No | 0.84 | 0.12, 6.25 | 0.86 |
| **Fever (paracetamol)** | | | |
| *Yes (reference)* | | | |
| No | 0.48 | 0.08, 3.22 | 0.43 |

[a] OR = Odds ratio
[b] 95% CI = 95% Confidence interval
[c] TMDS = Telemedicine and medication delivery service
[d] ORS = Oral rehydration solution

#### Table 20B. Child and visit characteristics associated with correct implementation of oral antibiotics: multivariable analysis

| Characteristic | Adjusted OR[a] | 95% CI[b] | *p*-value[a] |
| --- | --- | --- | --- |
| **Child age** | | | |
| *2 months to <2 yrs (reference)* | | | |
| 2 yrs to <5 yrs | 1.08 | 0.41, 2.95 | 0.87 |
| 5 yrs to 10 yrs | 0.15 | 0.04, 0.59 | 0.007 |
| **Child sex** | | | |
| *Female (reference)* | | | |
| Male | 0.52 | 0.21, 1.26 | 0.16 |
| **Repeat TMDS[c] user** | | | |
| *Yes (reference)* | | | |
| No | 0.37 | 0.12, 1.02 | 0.07 |
| **Type of service** | | | |
| *Medication delivery alone (reference)* | | | |
| In-person exam with medication delivery | 0.38 | 0.15, 0.95 | 0.04 |
| **Dehydration (ORS[d])** | | | |
| *Yes (reference)* | | | |
| No | 0.40 | 0.12, 1.36 | 0.14 |
| **Fever (paracetamol)** | | | |
| *Yes (reference)* | | | |
| No | 2.60 | 0.86, 9.02 | 0.11 |

[a] OR = Odds ratio
[b] 95% CI = 95% Confidence interval
[c] TMDS = Telemedicine and medication delivery service
[d] ORS = Oral rehydration solution

### Table 21B. Child and visit characteristics associated with initiation of oral rehydration solution (ORS): multivariable analysis

| Characteristic | Adjusted OR[a] | 95% CI[b] | *p*-value |
|---|---|---|---|
| **Child age** | | | |
| *2 months to <2 yrs (reference)* | | | |
| 2 yrs to <5 yrs | 0.31 | 0.14, 0.65 | 0.002 |
| 5 yrs to 10 yrs | 0.43 | 0.17, 1.06 | 0.06 |
| **Child sex** | | | |
| *Female (reference)* | | | |
| Male | 1.45 | 0.76, 2.78 | 0.26 |
| **Repeat TMDS[c] user** | | | |
| *Yes (reference)* | | | |
| No | 0.86 | 0.40, 1.78 | 0.68 |
| **Type of service** | | | |
| *Medication delivery alone (reference)* | | | |
| In-person exam with medication delivery | 0.82 | 0.38, 1.79 | 0.61 |
| **Systemic bacterial infection (oral antibiotics)** | | | |
| *Yes (reference)* | | | |
| No | 1.06 | 0.50, 2.24 | 0.88 |
| **Fever (paracetamol)** | | | |
| *Yes (reference)* | | | |
| No | 1.08 | 0.51, 2.31 | 0.84 |

[a] OR = Odds ratio
[b] 95% CI = 95% Confidence interval
[c] TMDS = Telemedicine and medication delivery service

### Table 22B. Child and visit characteristics associated with correct implementation of oral rehydration solution (ORS): multivariable analysis

| Characteristic | Adjusted OR[a] | 95% CI[b] | *p*-value |
| --- | --- | --- | --- |
| **Child age** | | | |
| *2 months to <2 yrs (reference)* | | | |
| 2 yrs to <5 yrs | 0.86 | 0.40, 1.86 | 0.69 |
| 5 yrs to 10 yrs | 0.72 | 0.30, 1.77 | 0.46 |
| **Child sex** | | | |
| *Female (reference)* | | | |
| Male | 0.85 | 0.44, 1.63 | 0.63 |
| **Repeat TMDS[c] user** | | | |
| *Yes (reference)* | | | |
| No | 0.79 | 0.36, 1.65 | 0.54 |
| **Type of service** | | | |
| *Medication delivery alone (reference)* | | | |
| In-person exam with medication delivery | 0.52 | 0.25, 1.09 | 0.08 |
| **Systemic bacterial infection (oral antibiotics)** | | | |
| *Yes (reference)* | | | |
| No | 0.68 | 0.32, 1.44 | 0.31 |
| **Fever (paracetamol)** | | | |
| *Yes (reference)* | | | |
| No | 0.63 | 0.30, 1.30 | 0.21 |

[a] OR = Odds ratio
[b] 95% CI = 95% Confidence interval
[c] TMDS = Telemedicine and medication delivery service

### Table 23B. Child and visit characteristics associated with initiation of liquid paracetamol: multivariable analysis

| Characteristic | Adjusted OR[a] | 95% CI[b] | *p*-value |
|---|---|---|---|
| **Child age** | | | |
| *2 months to <2 yrs (reference)* | | | |
| 2 yrs to <5 yrs | 0.81 | 0.21, 3.02 | 0.75 |
| 5 yrs to 10 yrs | 1.37 | 0.17, 29.40 | 0.79 |
| **Child sex** | | | |
| *Female (reference)* | | | |
| Male | 0.43 | 0.11, 1.45 | 0.19 |
| **Repeat TMDS[c] user** | | | |
| *Yes (reference)* | | | |
| No | Not estimable | | |
| **Type of service** | | | |
| *Medication delivery alone (reference)* | | | |
| In-person exam with medication delivery | 2.14 | 0.45, 15.60 | 0.38 |
| **Systemic bacterial infection (oral antibiotics)** | | | |
| *Yes (reference)* | | | |
| No | 0.98 | 0.27, 4.06 | 0.97 |
| **Dehydration (ORS[d])** | | | |
| *Yes (reference)* | | | |
| No | 1.38 | 0.21, 27.50 | 0.78 |

[a] OR = Odds ratio
[b] 95% CI = 95% Confidence interval
[c] TMDS = Telemedicine and medication delivery service
[d] ORS = Oral rehydration solution

### Table 24B. Child and visit characteristics associated with correct implementation of liquid paracetamol: multivariable analysis

| Characteristic | Adjusted OR[a] | 95% CI[b] | *p*-value |
|---|---|---|---|
| **Child age** | | | |
| *2 months to <2 yrs (reference)* | | | |
| 2 yrs to <5 yrs | 1.65 | 0.65, 4.39 | 0.30 |
| 5 yrs to 10 yrs | 0.82 | 0.23, 3.20 | 0.76 |
| **Child sex** | | | |
| *Female (reference)* | | | |
| Male | 1.13 | 0.49, 2.59 | 0.77 |
| **Repeat TMDS[c] user** | | | |
| *Yes (reference)* | | | |
| No | 0.38 | 0.12, 1.03 | 0.08 |
| **Type of service** | | | |
| *Medication delivery alone (reference)* | | | |
| In-person exam with medication delivery | 1.98 | 0.74, 5.81 | 0.19 |
| **Systemic bacterial infection (oral antibiotics)** | | | |
| *Yes (reference)* | | | |
| No | 1.26 | 0.51, 3.28 | 0.63 |
| **Dehydration (ORS[d])** | | | |
| *Yes (reference)* | | | |
| No | 0.82 | 0.24, 3.32 | 0.77 |

[a] OR = Odds ratio
[b] 95% CI = 95% Confidence interval
[c] TMDS = Telemedicine and medication delivery service
[d] ORS = Oral rehydration solution
